# Whose Voice Is the History? Ambient AI Scribes and the Framing of Emergency Department Histories

**DOI:** 10.64898/2026.11.30.26369324

**Authors:** Carl Preiksaitis, Austin Schoeffler, Jacob Morey, Derick D. Jones, Laura E. Walker, Heather A. Heaton, Jessica Schumann, Christian Rose

**Affiliations:** Department of Emergency Medicine, Stanford University School of Medicine, Palo Alto, California, USA; Department of Emergency Medicine, Mayo Clinic Health System, Mankato, Minnesota, USA; Department of Emergency Medicine, Mayo Clinic, Rochester, Minnesota, USA; Department of Emergency Medicine, University of Kansas School of Medicine, Kansas City, Kansas, USA

## Abstract

**BACKGROUND:** Ambient artificial intelligence (AI) scribes are widely deployed, but their effect on the wording of the clinical record, and on clinicians’ oversight of it, is unknown.

**METHODS:** We conducted a retrospective study of histories of present illness at a tertiary academic emergency department at Stanford. Phrases distinguishing histories with and without ambient AI contribution were identified in notes from February through August 2025 and tested in notes from September 2025 through September 2026 with clinician fixed-effects models. We also compared raw AI drafts, signed notes and visit transcripts in 1,033 encounters. The four primary outcomes were then tested at Mayo Clinic, which uses other ambient AI scribes.

**RESULTS:** Of 107,742 histories by 122 clinicians, 10,120 had AI contribution. These more often framed negative findings as the patient’s report (“reports no”; 63.4% vs 2.2%; adjusted difference, 62.4 percentage points; 95% CI, 57.3 to 67.5) and less often used “denies” (15.5% vs 48.9%; −36.7; 95% CI, −40.1 to −33.1). Experience and attribution wording increased (59.5 and 12.5 points), as did plain negation; explicit doubt markers were rare. None of the visit transcripts contained the “reports no” phrasing found in 738 AI drafts, yet about 90% of signed notes retained it. At Mayo Clinic (150 physicians; 176,946 histories), experience and attribution wording also increased (50.0 and 7.7 points), but “denies” decreased less (−10.2 points), giving way mainly to plain negation (14.0 points) rather than “reports no” framing (6.0 points).

**CONCLUSIONS:** Ambient AI contribution was associated with differences in how emergency department histories attributed the patient’s account: “denies” was largely replaced by plain negation and by “reports no” and experience framing, a convention of the model rather than the clinician, and clinicians kept that framing. With other scribes at Mayo Clinic, experience and attribution framing also appeared, but “reports no” did not.

## Introduction

Ambient artificial intelligence (AI) scribes, which capture the clinician-patient conversation and draft a clinical note, have spread rapidly, including in emergency departments (EDs) [1, 2], and their evaluation has focused on documentation time and clinician well-being [3–8]. Studies of note quality have rated notes globally or counted errors [9–11]; few have examined what the scribe does to the words of the record.

This is particularly relevant for the history of present illness (HPI), the clinician’s account of the patient’s story. Verbs such as “denies,” “reports” and “claims” present a statement as the patient’s testimony rather than the clinician’s finding. Such verbs can be neutral, but studies of stigmatizing language treat them as markers of doubt that are more common in notes about Black patients and that shape how later clinicians regard patients [12–18]. Patients prefer plain statements such as “does not drink alcohol” to “denies alcohol use” [19]. Language models shift the register and meaning of text they help write [20–22], but the only quantitative study of ambient note language examined syntax rather than attribution [23].

Propagation is one concern, because the ED history carries particular weight. It is often the first account of an episode of care and is read by clinicians who were not present. Notes are also used to train AI models [24], so changes introduced by scribes may carry into future models, which lose linguistic diversity when trained on model-generated text [25].

Oversight is a second concern. Clinicians tend to accept automated output, particularly under high workload [26, 27], so wording introduced by an AI scribe may enter the signed record unexamined.

We therefore described how ambient AI contribution changes the wording of ED histories, with attention to how the history presents the patient’s account. By the voice of the history we mean two things: the source of its words and to whom it attributes what it reports. Using raw drafts and visit transcripts, we examined where wording differences originated and whether clinicians retained them, and we tested the primary findings at Mayo Clinic.

## Methods

### Setting and Data

We conducted a retrospective study of clinician documentation in a high-volume tertiary academic ED at Stanford Hospital, following the STROBE guidelines. Microsoft DAX Copilot (incorporated into Microsoft Dragon Copilot in 2025) was integrated into the Epic electronic health record; clinicians recorded the conversation on a mobile application, and the draft populated note sections, including the HPI [1, 2]. Use was voluntary and chosen by the clinician for each encounter. The ED is organized into clinical zones: traditional beds (stretcher-based care, including resuscitation), vertical care (chair-based care), triage and lobby, telemedicine (on-site patients seen by video) and pediatrics [2].

The study cohort consisted of notes written by ED clinicians (attendings, advanced practice providers and trainees) from September 2025 through September 2026. Wording measures were developed in notes from February through August 2025 (development notes) and applied unchanged to the study cohort. Eligibility criteria are in the Supplementary Appendix. The Stanford University Institutional Review Board approved the study with a waiver of consent.

### Exposure and Text Processing

Epic note attribution data identify the source of each character in a note. A note had AI contribution if at least 1 character came from the ambient AI source, and no AI contribution if no characters came from that source, the encounter had no ambient session and attribution data were complete; the 7,804 study-period notes from encounters with an ambient session but no ambient characters were excluded as indeterminate. Ambient share was the proportion of characters from the ambient source. We extracted the HPI with rule-based section detection, masked identifiers and counted contiguous sequences of 1 to 4 words. Extraction failed in 0.3% of notes with AI contribution and 5.5% without (mostly templated notes); these were excluded.

### Wording Measures and Outcomes

In the development notes, we used an excess-vocabulary approach [20] to identify words and phrases that were more or less frequent in HPIs with AI contribution than in the same clinicians’ HPIs without it. Candidates ranked in a discovery group of 49 clinicians were reviewed in context, yielding 2,635 words and phrases that were grouped by literal matching rules into wording groups. Context screening and initial grouping were assisted by a large language model (gpt-6.0-sol, OpenAI; medium reasoning setting; accessed October 2026), and the investigators reviewed and approved the final set (Supplementary Appendix).

We selected as primary outcomes the presence of the 4 wording groups that most strongly differentiated notes with and without AI contribution in the development notes (phrases in Table S8): expanded negative reporting, in which a negative finding is framed as the patient’s report or experience (“reports no chest pain,” “has not experienced any fever”); the word “denies”; experience wording (“has been experiencing”); and attribution wording, which records the patient’s explanation for a symptom (“attributes the pain to”).

Secondary outcomes used keyword versions of published credibility lexicons [14, 17, 28]: evidentials (reporting verbs such as reports, denies and endorses) per 100 words; judgment words (adamant, apparently, claims, insists and states), also analyzed excluding “states,” which is often neutral in emergency documentation; quotation marks; and credibility-undermining and credibility-supporting keywords (Supplementary Appendix). We also distinguished plain negation (“does not,” “no history of,” “without”) from evidential negation (“denies,” “reports no”). One investigator, blinded to AI contribution, classified all credibility-undermining keyword (24) and judgment-word (21) hits in notes with AI contribution and a random sample without it (100 per measure) as questioning credibility, attributing a limited history to the patient’s condition, neutral or unclear. After this review, we added a sensitivity analysis restricted to keywords with no neutral uses.

Because language models can homogenize writing [21, 22, 29, 30], we sampled 10 notes with and 10 without AI contribution from each clinician with at least 10 of each. Similarity between 2 notes was the share of their distinct 4-word phrases that they had in common (the Jaccard index), because homogenization would change shared phrasing more than shared vocabulary. Convergence was the mean similarity between different clinicians’ notes with AI contribution divided by that without; values above 1 indicate that AI contribution made clinicians’ notes more alike. Clinician signature was the mean same-clinician similarity divided by the mean different-clinician similarity within each note type; a lower value with AI contribution means that individual phrasing was diluted.

### Drafts, Final Notes and Transcripts

We linked DAX drafts from August and September 2026 to final notes through session and encounter identifiers. For each wording group, retention was the proportion of drafts containing a group phrase that also appeared in the final HPI. We also determined whether the phrase occurred anywhere in the visit transcript and, as a positive control, the proportion of all draft words found in the transcript. We described DAX output over time from 2-week prevalence in notes with AI contribution and in raw drafts.

### External Replication

After the Stanford analyses were complete, the phrase lists and code were shared unchanged with Mayo Clinic (3 academic and 17 community EDs in 4 states), whose investigators applied them to final ED HPIs from December 2024 through March 2026 and returned aggregate results only. The Mayo Clinic Institutional Review Board approved the analysis. Ambient AI there was predominantly Abridge, with a small proportion of Ambience; the vendors could not be separated. Because character attribution was unavailable, exposure was a consent sentence that the ambient workflow inserts into the note. The primary population was attending physicians with both note types, compared with Stanford’s 105 attending physicians, using the same model with Mayo Clinic’s own chief-complaint groups; other clinicians were analyzed separately (Supplementary Appendix).

### Statistical Analysis

We estimated adjusted differences between HPIs with and without AI contribution using linear probability models (linear models for rates) that included clinician fixed effects and adjusted for patient age band, calendar month, acuity and chief-complaint group, among clinicians with both note types. Confidence intervals came from a clinician-cluster bootstrap with 2,000 replicates, and interval calibration was checked by within-clinician permutation (Supplementary Appendix). Primary outcomes were Holm-adjusted. For binary outcomes we also report adjusted ratios.

Additional analyses related outcomes to ambient share; compared adopters’ notes before and after first DAX use; tested for spillover into adopters’ own notes without AI contribution with an event study, using never-adopters for calendar trends; examined patient subgroups; and related draft editing and ambient share to clinicians’ prior use. The before-and-after and spillover analyses drew on all clinicians from February 2025 through September 2026; adopters were clinicians whose first note with AI contribution was in May 2025 or later. Sensitivity analyses adjusted for HPI length and for clinical zone and interpreter need, weighted clinicians equally, and restricted notes with AI contribution to those with at least 10% or 50% ambient share.

## Results

### Study Cohort

The study cohort included 107,742 HPIs written by 122 clinicians for 74,431 patients, of which 10,120 had AI contribution (Table 1). Notes with AI contribution were more common in the vertical care, triage and lobby, and telemedicine zones, and fewer were for patients with Emergency Severity Index level 2 (15.5% vs 28.7%).

**Table 1.**
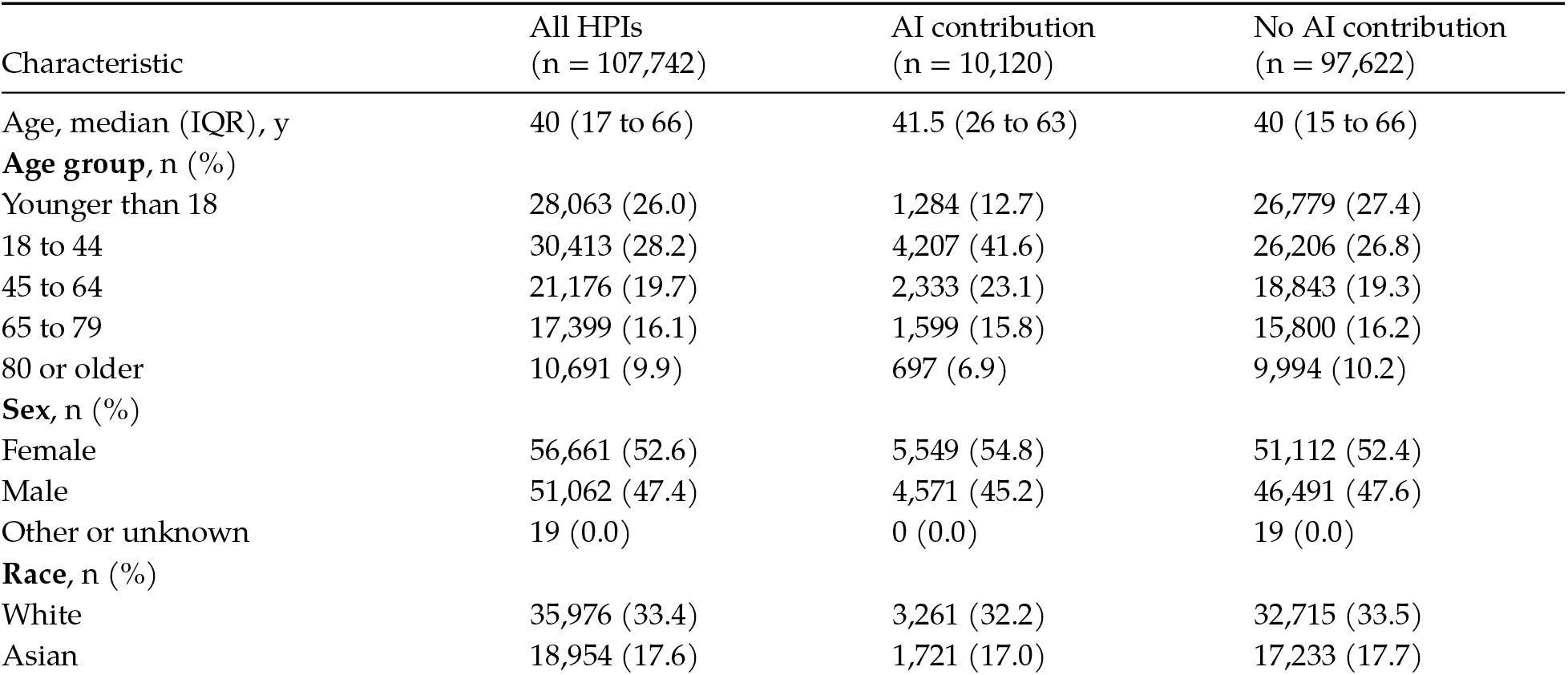
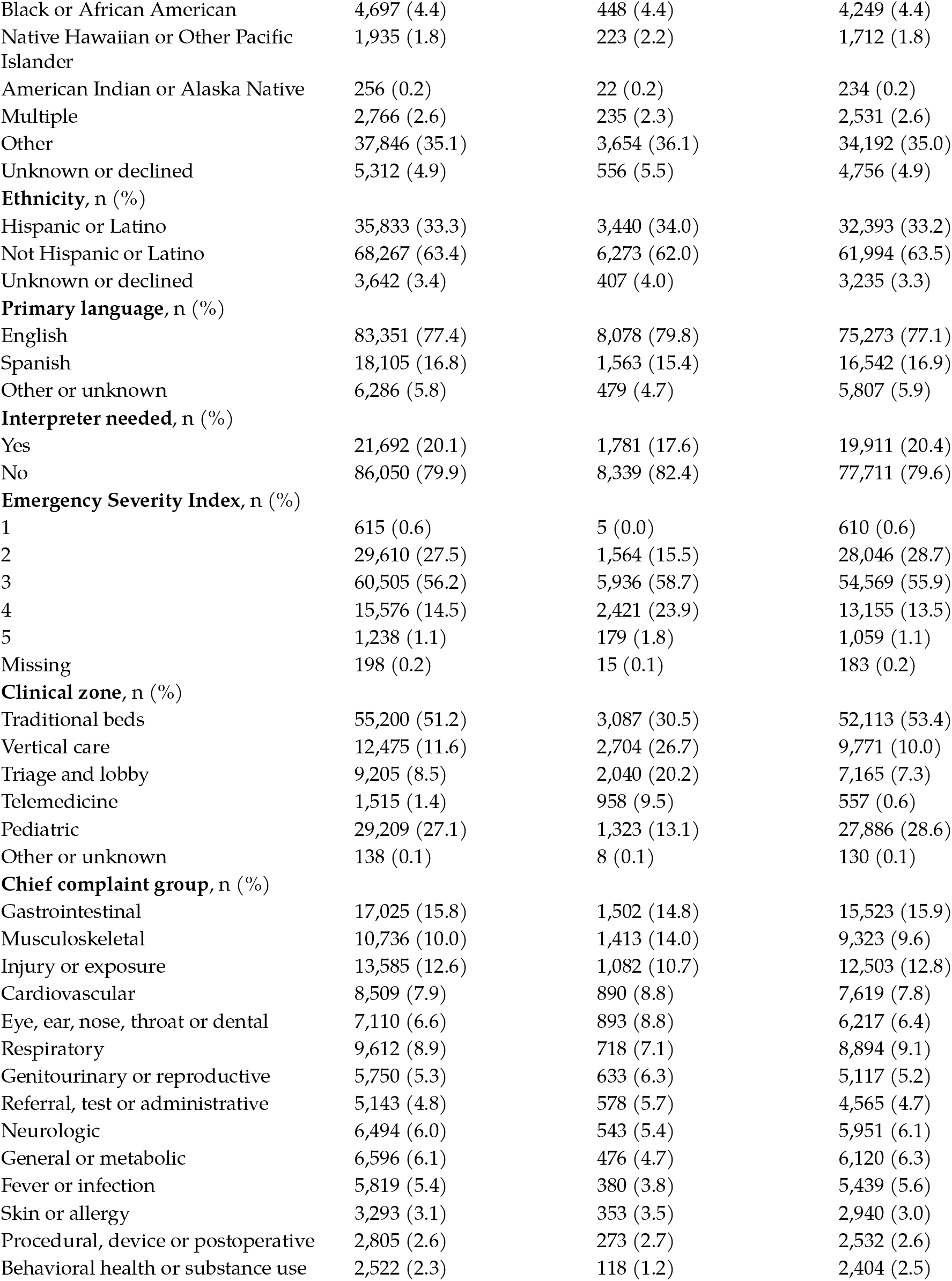
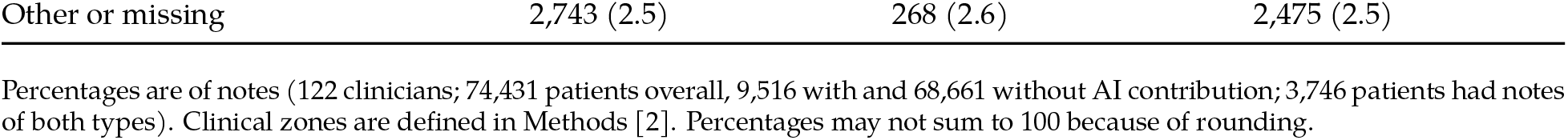
Patient and encounter characteristics of HPIs with and without AI contribution, September 2025 to September 2026.

| Characteristic | All HPIs<br>(n = 107,742) | AI contribution<br>(n = 10,120) | No AI contribution<br>(n = 97,622) |
|---|---|---|---|
| Age, median (IQR), y | 40 (17 to 66) | 41.5 (26 to 63) | 40 (15 to 66) |
| **Age group**, n (%) |  |  |  |
| Younger than 18 | 28,063 (26.0) | 1,284 (12.7) | 26,779 (27.4) |
| 18 to 44 | 30,413 (28.2) | 4,207 (41.6) | 26,206 (26.8) |
| 45 to 64 | 21,176 (19.7) | 2,333 (23.1) | 18,843 (19.3) |
| 65 to 79 | 17,399 (16.1) | 1,599 (15.8) | 15,800 (16.2) |
| 80 or older | 10,691 (9.9) | 697 (6.9) | 9,994 (10.2) |
| **Sex**, n (%) |  |  |  |
| Female | 56,661 (52.6) | 5,549 (54.8) | 51,112 (52.4) |
| Male | 51,062 (47.4) | 4,571 (45.2) | 46,491 (47.6) |
| Other or unknown | 19 (0.0) | 0 (0.0) | 19 (0.0) |
| **Race**, n (%) |  |  |  |
| White | 35,976 (33.4) | 3,261 (32.2) | 32,715 (33.5) |
| Asian | 18,954 (17.6) | 1,721 (17.0) | 17,233 (17.7) |
| Black or African American | 4,697 (4.4) | 448 (4.4) | 4,249 (4.4) |
| Native Hawaiian or Other Pacific Islander | 1,935 (1.8) | 223 (2.2) | 1,712 (1.8) |
| American Indian or Alaska Native | 256 (0.2) | 22 (0.2) | 234 (0.2) |
| Multiple | 2,766 (2.6) | 235 (2.3) | 2,531 (2.6) |
| Other | 37,846 (35.1) | 3,654 (36.1) | 34,192 (35.0) |
| Unknown or declined | 5,312 (4.9) | 556 (5.5) | 4,756 (4.9) |
| **Ethnicity**, n (%) |  |  |  |
| Hispanic or Latino | 35,833 (33.3) | 3,440 (34.0) | 32,393 (33.2) |
| Not Hispanic or Latino | 68,267 (63.4) | 6,273 (62.0) | 61,994 (63.5) |
| Unknown or declined | 3,642 (3.4) | 407 (4.0) | 3,235 (3.3) |
| **Primary language**, n (%) |  |  |  |
| English | 83,351 (77.4) | 8,078 (79.8) | 75,273 (77.1) |
| Spanish | 18,105 (16.8) | 1,563 (15.4) | 16,542 (16.9) |
| Other or unknown | 6,286 (5.8) | 479 (4.7) | 5,807 (5.9) |
| **Interpreter needed**, n (%) |  |  |  |
| Yes | 21,692 (20.1) | 1,781 (17.6) | 19,911 (20.4) |
| No | 86,050 (79.9) | 8,339 (82.4) | 77,711 (79.6) |
| **Emergency Severity Index**, n (%) |  |  |  |
| 1 | 615 (0.6) | 5 (0.0) | 610 (0.6) |
| 2 | 29,610 (27.5) | 1,564 (15.5) | 28,046 (28.7) |
| 3 | 60,505 (56.2) | 5,936 (58.7) | 54,569 (55.9) |
| 4 | 15,576 (14.5) | 2,421 (23.9) | 13,155 (13.5) |
| 5 | 1,238 (1.1) | 179 (1.8) | 1,059 (1.1) |
| Missing | 198 (0.2) | 15 (0.1) | 183 (0.2) |
| **Clinical zone**, n (%) |  |  |  |
| Traditional beds | 55,200 (51.2) | 3,087 (30.5) | 52,113 (53.4) |
| Vertical care | 12,475 (11.6) | 2,704 (26.7) | 9,771 (10.0) |
| Triage and lobby | 9,205 (8.5) | 2,040 (20.2) | 7,165 (7.3) |
| Telemedicine | 1,515 (1.4) | 958 (9.5) | 557 (0.6) |
| Pediatric | 29,209 (27.1) | 1,323 (13.1) | 27,886 (28.6) |
| Other or unknown | 138 (0.1) | 8 (0.1) | 130 (0.1) |
| **Chief complaint group**, n (%) |  |  |  |
| Gastrointestinal | 17,025 (15.8) | 1,502 (14.8) | 15,523 (15.9) |
| Musculoskeletal | 10,736 (10.0) | 1,413 (14.0) | 9,323 (9.6) |
| Injury or exposure | 13,585 (12.6) | 1,082 (10.7) | 12,503 (12.8) |
| Cardiovascular | 8,509 (7.9) | 890 (8.8) | 7,619 (7.8) |
| Eye, ear, nose, throat or dental | 7,110 (6.6) | 893 (8.8) | 6,217 (6.4) |
| Respiratory | 9,612 (8.9) | 718 (7.1) | 8,894 (9.1) |
| Genitourinary or reproductive | 5,750 (5.3) | 633 (6.3) | 5,117 (5.2) |
| Referral, test or administrative | 5,143 (4.8) | 578 (5.7) | 4,565 (4.7) |
| Neurologic | 6,494 (6.0) | 543 (5.4) | 5,951 (6.1) |
| General or metabolic | 6,596 (6.1) | 476 (4.7) | 6,120 (6.3) |
| Fever or infection | 5,819 (5.4) | 380 (3.8) | 5,439 (5.6) |
| Skin or allergy | 3,293 (3.1) | 353 (3.5) | 2,940 (3.0) |
| Procedural, device or postoperative | 2,805 (2.6) | 273 (2.7) | 2,532 (2.6) |
| Behavioral health or substance use | 2,522 (2.3) | 118 (1.2) | 2,404 (2.5) |
| Other or missing | 2,743 (2.5) | 268 (2.6) | 2,475 (2.5) |

Percentages are of notes (122 clinicians; 74,431 patients overall, 9,516 with and 68,661 without AI contribution; 3,746 patients had notes of both types). Clinical zones are defined in Methods [2]. Percentages may not sum to 100 because of rounding.

### Wording of the History

All 4 primary differences persisted in the study cohort (Figure 1). Expanded negative reporting appeared in 63.4% of HPIs with AI contribution and 2.2% of those without (adjusted difference, 62.4 percentage points; 95% CI, 57.3 to 67.5), and “denies” in 15.5% and 48.9%, respectively (adjusted difference, −36.7; 95% CI, −40.1 to −33.1). Experience wording (62.1% vs 3.4%; adjusted difference, 59.5; 95% CI, 56.0 to 62.8) and attribution wording (13.1% vs 0.9%; adjusted difference, 12.5; 95% CI, 11.3 to 13.8) were more common with AI contribution (all Holm-adjusted P<0.001). Negative reporting in any form did not differ (adjusted difference, 2.3; 95% CI, −1.1 to 5.1).

**Figure 1.**
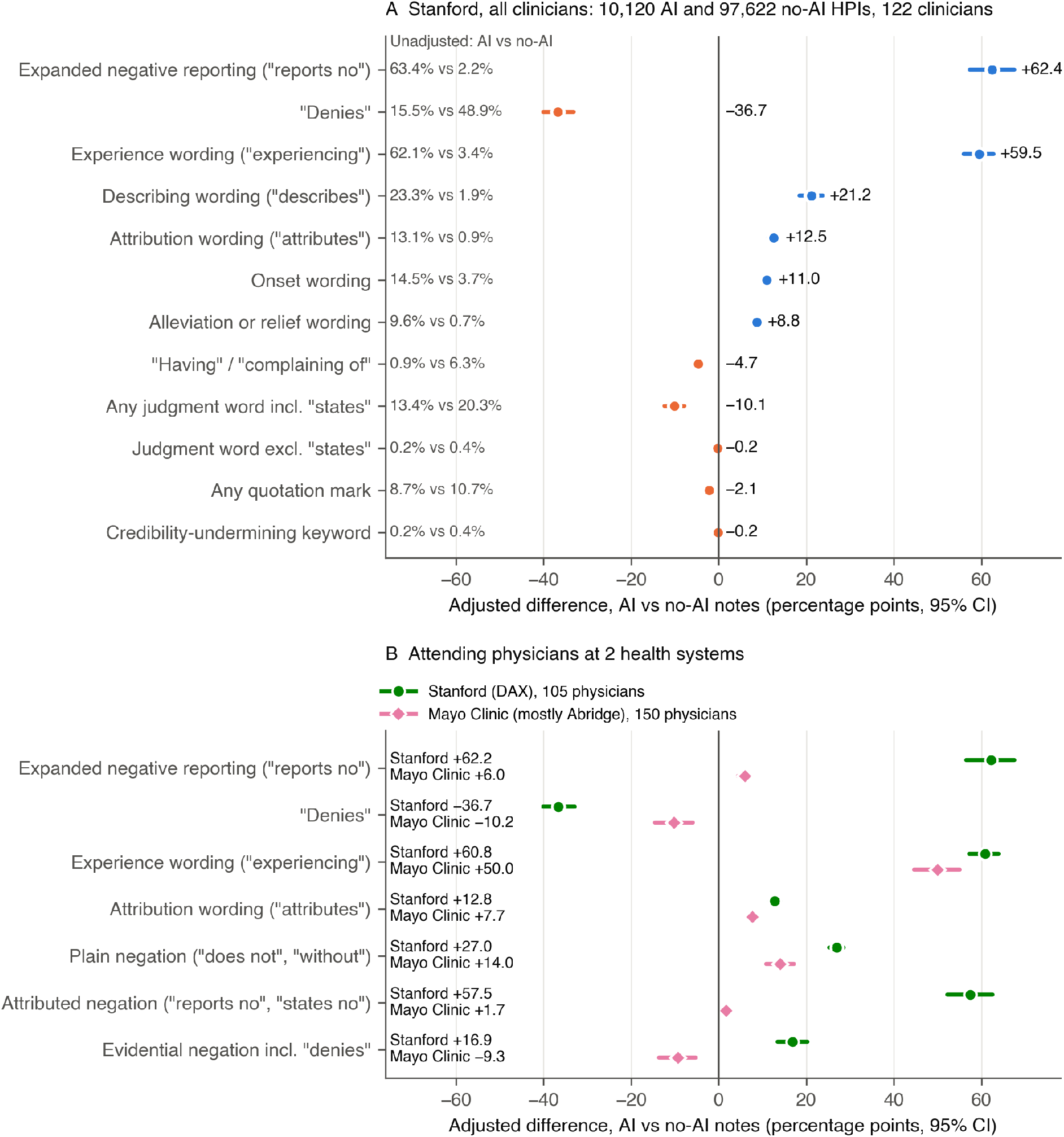
Wording in Histories of Present Illness (HPIs) with and without Ambient AI Contribution at Stanford and Mayo Clinic. Points show the adjusted difference (notes with AI contribution minus notes without) in the percentage of HPIs containing each wording group, with 95% confidence intervals. These come from linear probability models with clinician fixed effects and a clinician-cluster bootstrap, and some intervals are narrower than the marker. Panel A shows 122 Stanford clinicians, September 2025 to September 2026. Blue indicates wording more common and orange less common with AI contribution, and text beside the axis gives unadjusted percentages. The first four groups were the primary outcomes. Most judgment-word and credibility-keyword hits were neutral on manual review (Table S7). Panel B compares Stanford attending physicians (DAX; 105 physicians; 102,478 HPIs) with Mayo Clinic attending physicians (mostly Abridge; 150 physicians at 20 EDs; 176,946 HPIs, December 2024 to March 2026), using the same phrase lists, model and code. Wording groups, negation measures and the AI-contribution definitions are given in the Methods and in Tables S9 and S10.

Within notes with AI contribution, each 10-percentage-point increase in ambient share was associated with 2.2 more percentage points of expanded negative reporting (95% CI, 0.7 to 3.8) and 4.7 fewer points of “denies” (95% CI, −5.7 to −3.8). Among 74 adopters, comparisons of notes before and after first use gave similar estimates (61.8 and −44.3 points). Sensitivity analyses changed no primary estimate by more than 5 points, except “denies” (−44.9) among notes with at least 50% ambient share (Table S4).

### Reporting Verbs, Negation and Credibility Language

Total evidentials were similar (1.53 and 1.54 per 100 words; Table S2). Per 100 words, “denies” decreased with AI contribution (adjusted difference, −0.72; 95% CI, −0.78 to −0.66), while attributed forms such as “reports no” (0.51; 95% CI, 0.47 to 0.56) and plain negation (0.37; 95% CI, 0.33 to 0.41) increased (Figure 3A). Judgment words other than “states” appeared in 0.21% of notes with AI contribution and 0.43% of notes without (adjusted ratio, 0.52; 95% CI, 0.26 to 0.93), credibility-undermining keywords in 0.24% and 0.40% (0.57; 95% CI, 0.34 to 0.89) and quotation marks in 8.7% and 10.7% (0.80; 95% CI, 0.73 to 0.88) (Figure 3B). On review, fewer than half of credibility-undermining keyword hits (39 of 100) and about 1 in 10 judgment-word hits (10 of 100) questioned the patient’s credibility; most others were neutral uses (Table S7). Keywords with no neutral uses on review, such as “poor historian,” appeared in 8 notes (0.08%) with AI contribution and 197 (0.20%) without (adjusted ratio, 0.41).

### Drafts, Final Notes and Transcripts

In 1,033 draft-final pairs, the same phrase was retained in the final HPI in 94.7% of drafts with expanded negative reporting, 89.8% with experience wording and 85.9% with attribution wording (Figure 2). Final HPIs were identical to the draft in 42.8% of August and 52.6% of September pairs. “Reports no”-type phrasing occurred in the transcript for none of the 738 drafts that contained it, attribution wording for none of 92 and experience wording for 3 of 265, whereas a median of 61% to 62% of all draft words appeared in the transcript.

**Figure 2.**
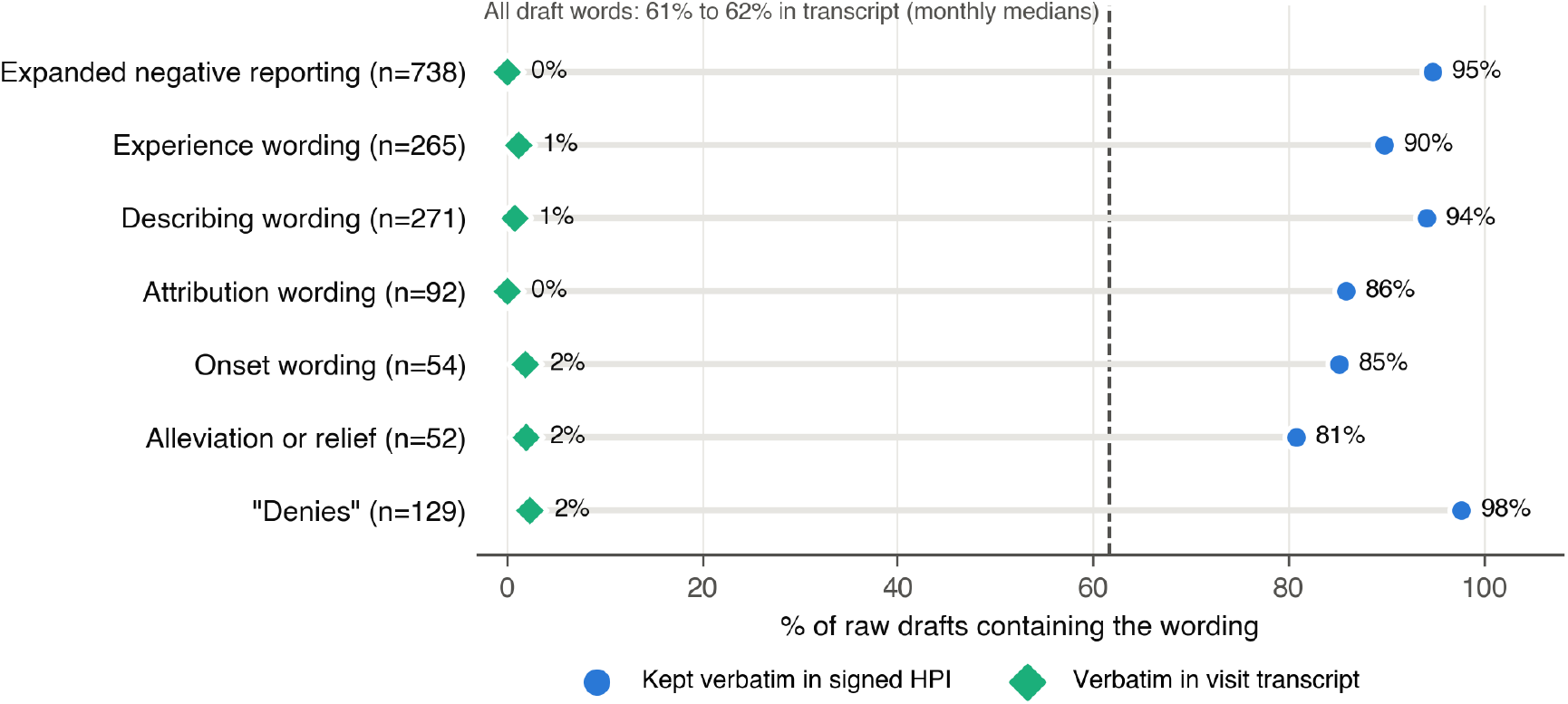
Origin and Retention of Wording in Raw AI Drafts, August and September 2026. The raw draft is the scribe’s text before clinician editing. Among raw drafts containing each wording group (n), circles show the percentage in which the phrase appeared verbatim in the signed HPI, and diamonds the percentage in the visit transcript. The dashed line is the median share of all distinct draft words found in the transcript (61% to 62% by month). Data are from 1,033 encounters with a linked draft, signed note and transcript; wording groups are defined in Figure 1. Confidence intervals are not shown because pairs share clinicians and patients; monthly results are in Table S3.

**Figure 3.**
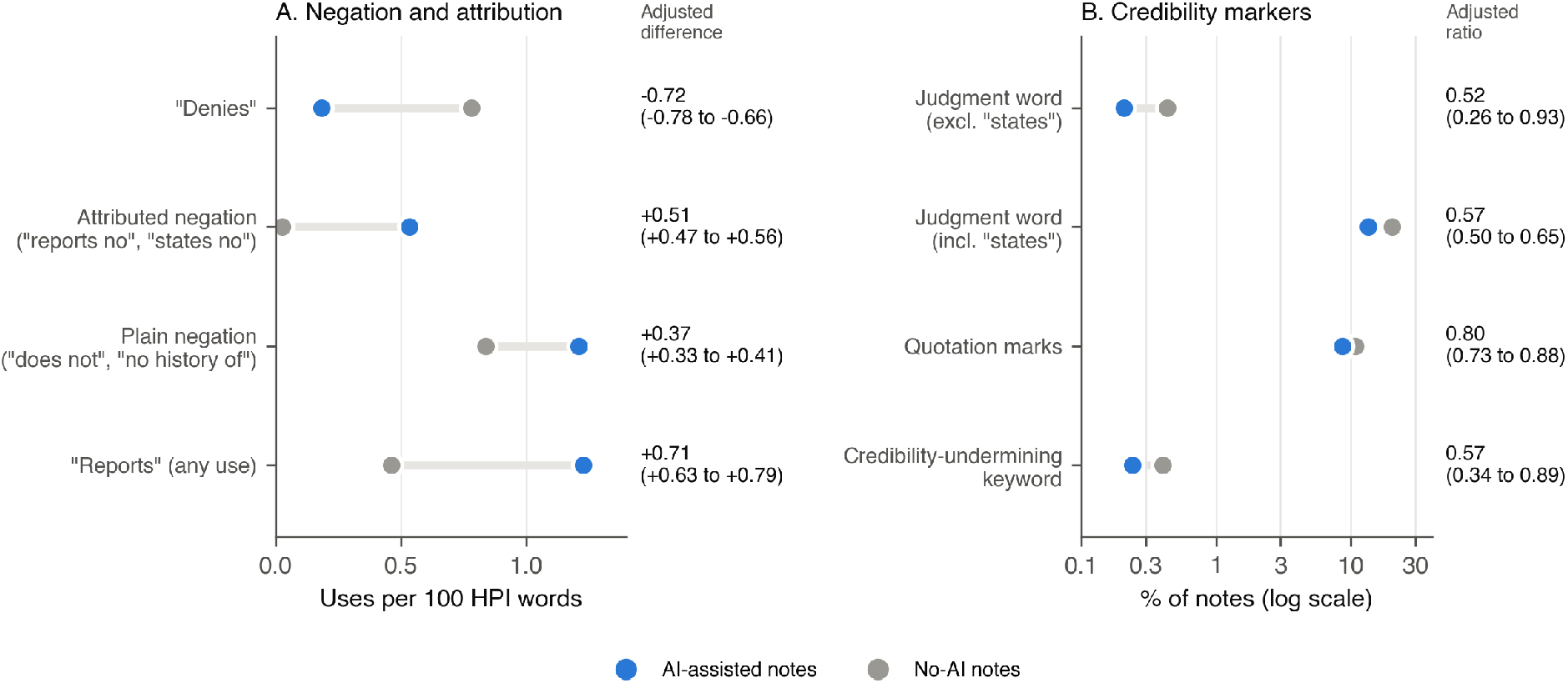
Negation, attribution and credibility markers in HPIs with and without AI contribution, September 2025 to September 2026. A: uses per 100 HPI words, with adjusted differences. B: percentage of notes on a log scale, with adjusted ratios. Credibility-supporting keywords (0 vs 22 notes) are omitted.

### Convergence, Clinician Signature and Spillover

Notes with AI contribution from different clinicians shared 7.8 times as many 4-word phrases as notes without AI contribution (95% CI, 6.7 to 9.0), and 2.9 times as many after removal of the 50 most frequent shared phrases. Notes from the same clinician shared more phrases than notes from different clinicians by a factor of 1.4 with AI contribution and 3.3 without it (ratio, 0.44; 95% CI, 0.25 to 0.83). Among 95 adopters and 148 never-adopters, DAX-associated wording in adopters’ notes without AI contribution did not rise after adoption (Figure S1). Differences were similar across patient race, ethnicity, sex, language and interpreter need (Supplementary Appendix).

### DAX Output Over Time

Wording in notes with AI contribution shifted in steps between July and September 2026 (experience wording, from about 65% to 24%; attribution wording, from about 17% to 8%), within the same clinicians and in raw drafts, while retention remained near 90% (Figure S2).

### External Replication

At Mayo Clinic, 150 attending physicians wrote 50,213 HPIs with ambient AI and 126,733 without. HPIs with AI more often contained experience wording (59.7% vs 7.5%; adjusted difference, 50.0 points; 95% CI, 44.6 to 55.1) and attribution wording (9.1% vs 1.1%; 7.7 points; 95% CI, 6.9 to 8.4), compared with 60.8- and 12.8-point differences among Stanford attending physicians. Expanded negative reporting (6.0 points; 95% CI, 4.4 to 7.3) and “denies” (−10.2; 95% CI, −14.5 to −5.9) shifted much less than at Stanford (62.2 and −36.7). The decrease in “denies” was accompanied mainly by increased plain negation (14.0 points; 95% CI, 10.8 to 17.2), with little increase in attributed negation such as “reports no” or “states no” (1.7 points; 95% CI, 0.3 to 2.7). Patterns were similar among advanced practice providers, trainees and all clinicians (Tables S9 and S10).

## Discussion

In more than 100,000 ED histories, ambient AI contribution changed how the patient’s account was attributed. “Denies” largely gave way to plain negation and “reports no,” symptoms became experiences, and patients’ explanations were recorded. This framing almost never appeared in the visit transcript: like “denies,” it is a documentation convention, here chosen by the model rather than the clinician, and clinicians kept about 90% of it in the signed note. At Mayo Clinic, with other scribes, experience and attribution framing recurred but negation framing differed, indicating that part of what the record says depends on the product. The question about ambient documentation therefore extends from how much time it saves to whose voice the record carries.

Unlike the only prior linguistic study of ambient notes, which found more syntactically complex outpatient histories [23], we found no change in readability; the largest differences concerned stance, resembling the impersonal register that language models introduce when they edit text [22]. Notes with AI contribution were more alike across clinicians, but this homogenization was partial: removing a small set of common phrases cut the excess from about 8-fold to 3-fold, and each clinician’s notes still resembled one another more than colleagues’ notes, although less so with AI contribution (1.4 vs 3.3). Concerns that ambient documentation erodes the clinician’s voice [29, 30] are only partly supported: the model narrowed differences between clinicians without erasing them.

The credibility findings cut both ways. At both health systems, ambient AI moved away from “denies,” which patients dislike [19], toward plain negation. Only DAX substituted “reports no,” yet “reports” is itself an evidential, a word that the stigmatizing-language literature counts as a marker of disbelief [14, 18]. Whether model-generated attribution conveys doubt to readers is untested; it may function as neutral attribution applied to every patient alike. Explicit doubt markers were rare and less common with AI contribution. The broader keyword lists performed poorly in emergency HPIs, so lexicon-based monitoring of bias in clinical notes [17, 28] is imprecise and confounded by AI contribution, and needs recalibration in context.

Clinicians retained the model’s framing and signed about half the histories unchanged, whereas AI-drafted replies to patient messages are used in only about a fifth of cases [31, 32]. An ambient draft arrives as the default text of a required note, and automation bias predicts high acceptance under workload [26, 27], although acceptance did not clearly rise with cumulative use (Supplementary Appendix). Ultimately, phrasing chosen by a model enters the legal record under the clinician’s signature. The abrupt 2026 shift, within the same clinicians and in raw drafts, suggests a model change rather than a change in use, which we could not confirm without a recorded version. Vendors may update models without public notice [33, 34]; Stanford receives no routine notice of updates, and clinicians cannot re-evaluate a change they cannot see [35]. Simple lexical surveillance detected this shift and could be added to health-system monitoring of deployed AI [36]; vendors should also record model versions.

This study has limitations. Clinicians chose when to use DAX, and use differed by clinical zone and acuity. Within-clinician, dose-response, before-and-after and transcript comparisons support the findings, but residual selection bias cannot be excluded. Attribution applies to whole notes, and HPI extraction failed more often without AI contribution. The credibility measures were keyword lexicons reviewed by one investigator, and the restricted measure was defined after review. The development notes and study cohort were separated in time rather than by clinician. Transcripts are speech-recognition output, and matching shows where framing originated, not whether content was accurate. Draft-final pairs were few, interdependent and from one product. Mayo Clinic had no drafts, transcripts or character attribution, identified AI notes by a consent sentence that clinicians could delete or some workflows, such as dictation, omit (either would bias estimates toward the null), pooled two vendors and differed in setting and period, so differences between the systems cannot be attributed to the vendor alone. Retention does not show how closely clinicians reviewed drafts, and we did not assess effects on readers, clinical decisions or patient outcomes.

In ED histories, ambient AI reframed the patient’s account in conventions of its own rather than the clinician’s, and clinicians kept that framing. Future studies should examine whether this framing changes how later readers perceive the patient’s credibility; evaluations of ambient documentation should include the voice of the record, and health systems should monitor deployed AI scribes, whose output differs between products and can shift over time.

## Declarations

### Ethics approval

The Stanford University Institutional Review Board approved the study with a waiver of informed consent (protocol 87435). The Mayo Clinic Institutional Review Board approved the replication (protocol 26-006456); encounters of patients who declined Minnesota research authorization were excluded.

### Funding

This study received no specific funding.

### Competing interests

The authors report no conflicts of interest.

### Data sharing

Note-level data contain protected health information and cannot be shared. The wording phrase lists, negation measures and analysis code used at both sites are available from the corresponding author, as is the full set of 2,635 phrases and group definitions.

### Author contributions

CP, CR, LEW, HAH and JS contributed to conceptualization, interpretation of the data and critical revision of the manuscript. AS contributed to conceptualization, data acquisition and critical review of the manuscript. CP, JM, and DDJ completed data analysis. CP and CR had full access to the Stanford data; JM and DDJ had full access to the Mayo Clinic data. Each author takes responsibility for the integrity of the data and the accuracy of the analysis at their site.

### Use of AI tools

A large language model (gpt-6.0-sol, OpenAI; medium reasoning setting; accessed October 2026) assisted with context screening and initial grouping of candidate phrases; the investigators reviewed and approved the final phrase set and group definitions (Methods and Supplementary Appendix). Additional AI tools (including OpenAI ChatGPT/Codex, Anthropic Claude, and Google Gemini) were used to varying degrees at several stages of the research and writing process, including brainstorming and refining ideas, obtaining critical feedback on analytic and conceptual approaches, and reviewing and editing language for clarity and concision. All AI-assisted output was critically reviewed, verified, and edited by the authors. The intellectual content, analyses, interpretations, and conclusions of this manuscript represent the authors’ own work, and the authors take full responsibility for the integrity and accuracy of the manuscript.

## SUPPLEMENTARY APPENDIX

## Section 1. Additional Methods

### Note eligibility and extraction

We included ED provider notes from the institutional data warehouse that had a single linked ED encounter and patient, a unique latest text version, a single linked author whose filing date matched that version and complete character-attribution records. We excluded notes from encounters with an ambient session but no characters from the ambient source (769 development-period and 7,804 study-period notes, from 155 clinicians in the study period) and notes reserved for development or review of the extraction rules. The final notes of 402 August 2026 draft-final pairs, which had been examined during development, were excluded from study-cohort contrasts. The history of present illness (HPI) was extracted with rule-based section detection; names, contact details, labeled identifiers and dates were masked. Extraction succeeded in 99.7% of study-cohort notes with AI contribution and 94.5% of notes without (99.5% and 93.9% in the development notes). Text was converted to lower case and split at punctuation and section boundaries before counting sequences of 1 to 4 words.

### Development of wording measures

In the development notes (February through August 2025), every word and phrase of 1 to 4 words was ranked in a discovery group of 49 clinicians by its adjusted difference in prevalence between the same clinicians’ HPIs with and without AI contribution and by its stabilized log relative prevalence, separately for phrases more and less frequent with AI contribution and by phrase length, an excess-vocabulary approach (S1). Highly ranked candidates were reviewed in their note context. Context screening and initial grouping were performed with the assistance of a large language model (gpt-6.0-sol, OpenAI; medium reasoning setting; accessed October 2026); the investigators reviewed and approved the final set of 2,635 words and phrases and the group definitions. Literal matching rules assigned phrases to 6 broad and 19 narrower wording groups; a note contained a group if it contained any member phrase. Development estimates (Table S1) are from development-period clinicians who were not used to rank candidates. Groups were then fixed and applied unchanged to the study cohort.

### Credibility and negation measures

Keyword versions of published lexicons were used (S2 to S4). Evidentials were counted per 100 words following the published appendix rules: complains, denies and endorses in all tenses; reports and reporting, says and saying, and notes and noting, excluding reported, said and noted; and tells me in all tenses. Judgment words were adamant, apparently, claims, insists and states, analyzed with and without states. Quotation marks were recorded in the HPI. Credibility-undermining keywords used the keyword list on which Beach et al. based their credibility classifier (S3, S4): adamant, claims, insists, malingering, drug or narcotic seeking, secondary gain and their variants, together with descriptions of a poor, unreliable, challenging, limited or inconsistent historian. Credibility-supporting keywords described an excellent, very good, good, reliable or detailed historian. Plain negation included negated auxiliary verbs (for example, “does not,” “has not”), “has no,” “no history of,” “no prior,” “no known,” “no recent,” “no previous” and “without.” Evidential negation included “denies” and reporting verbs followed by a negative (“reports no,” “states no,” “notes no”); “denies” and the other attributed forms were also analyzed separately. These measures have not been validated as expressions of doubt in emergency documentation.

### Manual review of keyword hits

One investigator reviewed every credibility-undermining keyword hit (24) and judgment-word hit excluding “states” (21) in notes with AI contribution, and a random sample of hits in notes without AI contribution (76 of 391 and 79 of 423), to give 100 hits per measure. Hits were shown in random order as about 300 characters of HPI text on either side of the keyword, without note identifiers or AI-contribution status, in a local application on the governed workstation. Each hit was classified as questioning the patient’s credibility; attributing a limited history to the patient’s condition, such as dementia, delirium or altered mental status, intoxication, sedation, aphasia or a communication barrier; neutral or clinical use; or unclear. Structured history-limitation fields were not part of the extracted HPI. After review, a restricted credibility measure was defined as the historian phrases together with malingering, drug or narcotic seeking and secondary gain, the keywords with no neutral uses on review, and was analyzed with the same model.

### Convergence and clinician signature

From each of 107 clinicians with at least 10 notes of each type, 10 notes with and 10 without AI contribution were sampled. Similarity was the Jaccard index of 2 notes’ sets of 4-word phrases. Convergence was the ratio of mean similarity between notes of different clinicians with AI contribution to that without AI contribution, repeated after removal of the 50 and 200 most frequent shared phrases. Clinician signature was the ratio of mean same-clinician to mean different-clinician similarity within each note type. Intervals came from a clinician-cluster bootstrap.

### Draft, final note and transcript comparison

DAX exports from August and September 2026 were linked to final ED notes through ambient session and encounter identifiers, using the latest unambiguous export as the raw draft. Sessions with conflicting latest drafts, more than 1 linked final note, unresolved user identity or a reserved note were excluded. For each wording group, pairs were classified by whether the group appeared in both texts, the draft only, the final note only or neither. Editing was measured as the proportion of draft tokens retained in order and the ratio of final to draft length. Transcript grounding was exact phrase matching; the positive control was the proportion of all draft words and 2-word phrases found in the transcript. Pairs were connected through shared users, patients and authors, so no intervals are given.

### External replication at Mayo Clinic

Data were final ED notes from 20 Mayo Clinic EDs (3 academic and 17 community, in 4 states), December 2024 through March 2026. The Mayo Clinic Institutional Review Board approved the analysis (26-006456), and only aggregate results left Mayo Clinic. One ED provider narrative note was retained per encounter. Attestation, transfer-of-care and other supplementary notes without a full narrative structure (an HPI plus an examination or medical decision-making section) were excluded, as were notes without an extractable HPI and encounters of patients who declined Minnesota research authorization. HPIs were isolated with rule-based detection of “History of Present Illness” headers and variants; if no HPI header was present, the Subjective section was used after removal of the chief complaint. Across the full note corpus, an HPI was extracted from 99.97% of notes with ambient AI and 95.8% of notes without. A note was classified as AI-generated if it contained the consent sentence that the ambient workflow inserts. Note authors were classified as attending physicians, advanced practice providers (physician assistants and nurse practitioners) or residents and fellows by matching each note’s author to the encounter’s Epic role assignment and provider type, so the attending-physician population excludes encounters whose retained note was written by a trainee. Models were those of the main analysis, adjusted for age band (younger than 18, 18 to 44, 45 to 64, 65 to 79 and 80 years or older), calendar month, Emergency Severity Index and Mayo Clinic’s own grouped chief complaints.

### Statistical analysis

Models were linear probability models (linear models for rates) with clinician fixed effects, adjusted for age band, calendar month, Emergency Severity Index and chief-complaint group, fitted among clinicians with both note types. Percentile intervals came from a clinician-cluster bootstrap (2,000 replicates) and were checked against cluster-robust standard errors and a full-design estimator. For each primary and credibility outcome, 200 within-clinician permutations of the exposure were run; intervals were reported only for outcomes for which intervals excluded zero in no more than 7.5% of permutations and each exposure group had at least 20 notes with the outcome from at least 5 clinicians. Primary outcomes were adjusted with the Holm method. The adjusted ratio was the mean with AI contribution divided by that mean minus the adjusted difference, with intervals from the same bootstrap.

Clinical zone was assigned from the ED care area in which the patient was located when first marked as in process (patient status “In Process”); if that area was a non-treatment space (EMS hold, transport or radiology), the next care area was used. Care areas were grouped into clinical zones following prior work at the institution (S5): traditional beds (including the alpha and resuscitation areas), vertical care, triage and lobby, telemedicine and pediatric.

Change in DAX output over time was described by 2-week prevalence of wording groups in notes with AI contribution, with periods of fewer than 30 such notes omitted, and by wording in raw drafts. Within-clinician change was assessed among clinicians with notes with AI contribution before and after mid-2026. To examine a rise in AI-note wording in mid-2025, notes with AI contribution from March through June 2025 were compared with those from August through October 2025, overall, among continuing users weighted to the earlier mix of clinicians, and within clinicians with at least 10 such notes in both periods.

## Section 2. Supplementary Results

**Table S1.** Wording groups in HPIs with and without AI contribution, September 2025 to September 2026.

| **Wording group** | **AI contribution, n (%) of 10,120** | **No AI contribution, n (%) of 97,622** | **Adjusted difference, percentage points (95% CI)** | **Development notes, percentage points** |
|---|---|---|---|---|
| Expanded negative reporting* | 6,415 (63.4) | 2,115 (2.2) | 62.4 (57.3 to 67.5) | 43.1 |
| “Denies”* | 1,564 (15.5) | 47,758 (48.9) | −36.7 (−40.1 to −33.1) | −47.1 |
| Experience wording* | 6,285 (62.1) | 3,285 (3.4) | 59.5 (56.0 to 62.8) | 45.7 |
| Attribution wording* | 1,321 (13.1) | 838 (0.9) | 12.5 (11.3 to 13.8) | 9.2 |
| Describing wording | 2,353 (23.3) | 1,843 (1.9) | 21.2 (18.5 to 23.8) | 7.9 |
| Onset wording | 1,468 (14.5) | 3,643 (3.7) | 11.0 (9.9 to 12.1) | 7.2 |
| Degree or consequence wording | 1,021 (10.1) | 1,012 (1.0) | 9.3 (8.4 to 10.1) | 10.8 |
| Alleviation or relief wording | 967 (9.6) | 678 (0.7) | 8.8 (7.9 to 9.6) | 10.2 |
| “Having” or “complaining of” | 95 (0.9) | 6,188 (6.3) | −4.7 (−5.3 to −4.1) | −3.6 |
| Negative reporting, any form | 7,900 (78.1) | 72,492 (74.3) | 2.3 (−1.1 to 5.1) | −6.9 |

\*Primary outcome; all Holm-adjusted P<0.001. Adjusted for clinician (fixed effects), age band, calendar month, acuity and chief-complaint group; 122 clinicians. Groups overlap and are literal phrase sets.

**Table S2.** Reporting verbs and credibility language.

| **Measure** | **AI contribution** | **No AI contribution** | **Adjusted difference (95% CI)** | **Adjusted ratio (95% CI)** |
|---|---|---|---|---|
| Evidentials per 100 words | 1.53 | 1.54 | −0.19 (−0.29 to −0.09) |  |
| Evidentials per 100 words, excluding “denies” | 1.35 | 0.76 | 0.53 (0.44 to 0.61) |  |
| “Reports” or “reporting” per note | 2.38 | 0.57 | 1.81 (1.64 to 1.99) |  |
| “Denies” forms per note | 0.27 | 0.91 | −0.77 (−0.84 to −0.70) |  |
| “Endorses” forms per note | 0.01 | 0.17 | −0.17 (−0.18 to −0.15) |  |
| Any judgment word, % of notes | 13.4 | 20.3 | −10.1 (−12.4 to −7.9) | 0.57 (0.50 to 0.65) |
| Judgment word excluding “states,” % | 0.21 | 0.43 | −0.19 (−0.38 to −0.02) | 0.52 (0.26 to 0.93) |
| Any quotation mark, % | 8.7 | 10.7 | −2.1 (−3.0 to −1.3) | 0.80 (0.73 to 0.88) |
| Credibility-undermining keyword, % | 0.24 | 0.40 | −0.18 (−0.32 to −0.04) | 0.57 (0.34 to 0.89) |
| Restricted credibility keywords, % | 0.08 | 0.20 | Too few notes with AI contribution (8) for an interval | 0.41 |
| Credibility-supporting keyword, notes | 0 | 22 | Too sparse for an interval |  |

Adjusted ratio is given for binary outcomes. Raw rates are unadjusted means; adjusted differences are within clinician. Restricted credibility keywords (historian phrases, malingering, drug or narcotic seeking and secondary gain) were defined after manual review (Table S7).

**Table S3.** Draft to final note and transcript, August and September 2026.

| **Wording in raw draft** | **August: drafts** | **August: same phrase in final** | **August: in transcript** | **September: drafts** | **September: same phrase in final** | **September: in transcript** |
|---|---|---|---|---|---|---|
| Expanded negative reporting | 283 | 267 (94.3%) | 0 | 455 | 432 (94.9%) | 0 |
| Experience wording | 139 | 128 (92.1%) | 2 | 126 | 110 (87.3%) | 1 |
| Describing wording | 93 | 89 (95.7%) | 1 | 178 | 166 (93.3%) | 1 |
| Attribution wording | 42 | 35 (83.3%) | 0 | 50 | 44 (88.0%) | 0 |
| Alleviation or relief | 19 | 14 (73.7%) | 1 | 33 | 28 (84.8%) | 0 |
| Onset wording | 25 | 19 (76.0%) | 0 | 29 | 27 (93.1%) | 1 |
| “Denies” | 57 | 55 (96.5%) | 2 | 72 | 71 (98.6%) | 1 |

Pairs: 402 in August and 631 in September. Added by clinicians (final note only): “denies” in 40 and 61 pairs; abbreviations in 37 and 36. Final HPI identical to the draft: 42.8% and 52.6%. A median of 61% of all draft words appeared in the transcript.

**Table S4.** Primary estimates under alternative specifications, percentage points (95% CI)

| **Outcome** | **Main analysis** | **Adjusted for clinical zone and interpreter need** | **Equal clinician weights** | **Ambient share 10% or more** | **Ambient share 50% or more** | **Before and after adoption (74 adopters)** |
|---|---|---|---|---|---|---|
| Expanded negative reporting | 62.4 (57.3 to 67.5) | 62.8 (57.8 to 67.8) | 63.2 (57.2 to 69.2) | 63.8 (58.6 to 69.1) | 66.9 (56.7 to 75.9) | 61.8 |
| “Denies” | −36.7 (−40.1 to −33.1) | −33.3 (−36.6 to −29.8) | −36.0 (−40.0 to −31.6) | −38.1 (−41.6 to −34.3) | −44.9 (−49.0 to −39.7) | −44.3 |
| Experience wording | 59.5 (56.0 to 62.8) | 59.7 (56.1 to 62.9) | 54.5 (48.4 to 60.2) | 60.3 (56.6 to 63.7) | 58.4 (51.1 to 64.7) | 75.0 |
| Attribution wording | 12.5 (11.3 to 13.8) | 12.5 (11.3 to 13.7) | 12.5 (10.8 to 14.5) | 13.1 (11.9 to 14.4) | 15.8 (12.9 to 18.9) | 9.2 |

Within notes with AI contribution, each 10-point increase in ambient share was associated with 2.2 more percentage points of expanded negative reporting (95% CI, 0.7 to 3.8), 4.7 fewer points of “denies” (95% CI, −5.7 to −3.8) and 1.7 more points of attribution wording (95% CI, 0.8 to 2.6). Adjustment for HPI length changed estimates little, and expanded negative reporting and attribution wording were stable by quarter. Ambient-share columns restrict notes with AI contribution to those in which at least 10% or 50% of note characters came from the ambient source (9,366 notes from 122 clinicians; 888 notes from 65 clinicians). The 176 notes with AI contribution (1.7%) with an ambient share of 5% or less resembled notes without AI contribution (expanded negative reporting, 17.6%; “denies,” 47.2%).

**Table S5.** Clinician signature: ratio of same-clinician to different-clinician similarity (95% CI)

| **Shared phrases removed** | **AI contribution** | **No AI contribution** | **Ratio, AI to no AI** |
|---|---|---|---|
| None | 1.42 (1.33 to 1.53) | 3.26 (1.72 to 5.72) | 0.44 (0.25 to 0.83) |
| 50 most frequent | 1.71 (1.52 to 1.91) | 4.23 (2.05 to 7.50) | 0.40 (0.22 to 0.83) |
| 200 most frequent | 1.85 (1.56 to 2.18) | 6.30 (2.71 to 11.84) | 0.29 (0.15 to 0.68) |

107 clinicians, 10 notes of each type per clinician. Convergence (different-clinician similarity, AI contribution relative to none) was 7.8 (95% CI, 6.7 to 9.0) with no phrases removed and 2.9 to 3.0 after removal of the 50 or 200 most frequent shared phrases.

**Table S6.** Wording in notes with AI contribution before and after the mid-2025 increase in DAX users.

| **Wording** | **March to June 2025** | **August to October 2025, all users** | **Continuing users, weighted to earlier clinician mix** | **New users** |
|---|---|---|---|---|
| Expanded negative reporting | 40.8% | 60.0% | 40.4% | 66.8% |
| Experience wording | 60.2% | 70.3% | 54.0% | 76.8% |
| “Denies” | 3.1% | 14.6% | 6.9% | 17.9% |
| Attribution wording | 12.4% | 10.3% | 9.8% | 10.6% |

686 notes with AI contribution from 47 clinicians in March to June and 1,779 from 92 clinicians in August to October 2025; 961 of the later notes (54%) were from clinicians with no earlier notes with AI contribution. Within the 11 clinicians with at least 10 such notes in both periods, expanded negative reporting changed by −5.8 points (95% CI, −21.4 to 9.9); “denies” rose by 6.4 points in their notes with AI contribution and by 9.2 points in their notes without it.

**Table S7.** Manual review of credibility-undermining keyword and judgment-word hits.

| **Hits reviewed** | **Hits, n** | **Questions credibility, n (%)** | **Condition-related limitation, n (%)** | **Neutral or clinical use, n (%)** |
|---|---|---|---|---|
| Credibility-undermining keywords, AI contribution (all hits) | 24 | 9 (38) | 1 (4) | 14 (58) |
| Credibility-undermining keywords, no AI contribution (sample) | 76 | 30 (39) | 10 (13) | 36 (47) |
| Restricted keywords, AI contribution | 8 | 7 | 1 | 0 |
| Restricted keywords, no AI contribution | 35 | 25 | 10 | 0 |
| Other undermining keywords, AI contribution | 16 | 2 | 0 | 14 |
| Other undermining keywords, no AI contribution | 41 | 5 | 0 | 36 |
| Judgment words excluding “states,” AI contribution (all hits) | 21 | 1 (5) | 0 | 20 (95) |
| Judgment words excluding “states,” no AI contribution (sample) | 79 | 9 (11) | 0 | 70 (89) |
| Poor historian | 24 | 16 | 8 | 0 |
| Limited historian | 12 | 10 | 2 | 0 |
| Unreliable or challenging historian | 3 | 2 | 1 | 0 |
| Malingering, drug seeking or secondary gain | 4 | 4 | 0 | 0 |
| Adamant or adamantly | 46 | 2 | 0 | 44 |
| Claim, claims, claimed or claiming | 45 | 8 | 0 | 37 |
| Apparently | 39 | 3 | 0 | 36 |
| Insist, insists, insisted or insisting | 27 | 4 | 0 | 23 |

Restricted keywords are the historian phrases, malingering, drug or narcotic seeking and secondary gain; other undermining keywords are adamant, claims and insists and their variants. Adamant, claims and insists appear in both lists, so a note could be sampled under each. No hit was classified as unclear. Sampled hits from notes without AI contribution are unweighted. Adamant, claims or insists without malingering, drug or narcotic seeking or secondary gain appeared in 16 notes (0.16%) with AI contribution and 195 (0.20%) without (adjusted ratio, 0.70), too few with AI contribution for an interval.

**Table S8.** Phrases defining the primary wording groups.

| **Wording group (phrases, n)** | **Member phrases** |
|---|---|
| Expanded negative reporting (58) | also reports no recent; did not experience; did not experience any; does not experience; does not experience any; does not report; does not report any; has not experienced; has not experienced any; he does not report; he has not experienced; he is not experiencing; he reports no chest; he reports no fever; he reports no numbness; he reports no recent; is not experiencing; is not experiencing any; not experiencing; not experiencing any; reports no; reports no abdominal; reports no abdominal pain; reports no associated; reports no changes in; reports no chest; reports no chest pain; reports no difficulty; reports no family; reports no family history; reports no fever; reports no fever or; reports no fevers; reports no fevers or; reports no head; reports no head trauma; reports no leg; reports no leg swelling; reports no nausea; reports no numbness; reports no numbness or; reports no pain during; reports no presence; reports no presence of; reports no recent; reports no recent falls; reports no urinary; reports no urinary symptoms; she does not experience; she does not report; she has not experienced; she is not experiencing; she reports no; she reports no associated; she reports no chest; she reports no fever; she reports no fevers; she reports no recent |
| Experience wording (101) | also experienced; also experiences; been experiencing; been experiencing a; been experiencing persistent; been experiencing severe; began experiencing; began experiencing a; began experiencing symptoms; but experiences; did not experience; did not experience any; does experience; does not experience; does not experience any; experience any; experience pain; experience with; experience with such; experienced a; experienced a fall; experienced a sudden; experienced an; experienced an episode; experienced an episode of; experienced any; experienced nausea; experienced pain; experienced severe; experienced significant; experiences pain; experiencing a; experiencing any; experiencing pain in; experiencing pain in her; experiencing persistent; experiencing right; experiencing severe; experiencing significant; experiencing symptoms; first experience; first experience with; first experience with such; has been experiencing; has been experiencing a; has been experiencing intermittent; has been experiencing persistent; has experienced; has not experienced; has not experienced any; he experienced; he experienced a; he experiences; he has been experiencing; he has not experienced; he is not experiencing; he occasionally experiences; he reports experiencing; is currently experiencing; is not experiencing; is not experiencing any; not experience; not experience any; not experienced; not experienced any; not experiencing; not experiencing any; occasionally experiences; patient began experiencing; patient experienced; patient experienced a; patient experienced a fall; patient has been experiencing; patient reports experiencing; patient reports experiencing a; reports experiencing; reports experiencing a; reports experiencing chest; reports experiencing chest pain; reports experiencing intermittent; reports experiencing pain; reports experiencing pain in; reports experiencing severe; she also experienced; she also experiences; she began experiencing; she does not experience; she experienced; she experienced a; she experienced a fall; she experienced an; she experiences; she has been experiencing; she has not experienced; she is not experiencing; she reports experiencing; the patient began experiencing; the patient experienced; the patient experienced a; the patient reports experiencing; they experienced |
| Attribution wording (14) | attributed to; attributed to a; attributes to; attributes to a; he attributes; he attributes to; initially attributed; initially attributed to; she initially attributed to; which he attributes; which he attributes to; which she attributes; which she attributes to; which she initially attributed |
| “Denies” (1) | denies |

Text was converted to lower case and split at punctuation and section boundaries; a note contained a group if any member phrase occurred as a contiguous word sequence. Matching is literal: “experiencing” alone does not define experience wording, which includes forms such as “experienced,” “experiences” and “began experiencing.” The “denies” outcome is the word “denies” only. Groups can overlap; negated experience phrases, for example, belong to both expanded negative reporting and experience wording. The full set of 2,635 phrases and group definitions is available from the authors.

**Table S9.** Primary wording outcomes and negation forms at Mayo Clinic and Stanford, attending physicians.

| **Measure** | **Mayo Clinic, AI vs no AI, %** | **Mayo Clinic, adjusted difference, percentage points (95% CI)** | **Stanford, AI vs no AI, %** | **Stanford, adjusted difference, percentage points (95% CI)** |
|---|---|---|---|---|
| *Primary wording outcomes* |  |  |  |  |
| Expanded negative reporting | 9.0 vs 2.4 | 6.0 (4.4 to 7.3) | 63.8 vs 2.2 | 62.2 (56.5 to 67.5) |
| “Denies” | 38.0 vs 46.7 | −10.2 (−14.5 to −5.9) | 13.8 vs 48.6 | −36.7 (−40.0 to −32.9) |
| Experience wording | 59.7 vs 7.5 | 50.0 (44.6 to 55.1) | 63.4 vs 3.3 | 60.8 (57.3 to 63.9) |
| Attribution wording | 9.1 vs 1.1 | 7.7 (6.9 to 8.4) | 13.7 vs 0.8 | 12.8 (11.6 to 14.1) |
| *Negation forms, % of HPIs* |  |  |  |  |
| Plain negation (“does not,” “no history of,” “without”) | 79.7 vs 67.0 | 14.0 (10.8 to 17.2) | 84.9 vs 57.0 | 27.0 (25.3 to 28.6) |
| Attributed negation (“reports no,” “states no”) | 5.2 vs 3.0 | 1.7 (0.3 to 2.7) | 59.9 vs 2.7 | 57.5 (52.2 to 62.6) |
| “Denies,” “denied” or “denying” | 39.0 vs 47.4 | −10.3 (−14.6 to −6.1) | 14.2 vs 49.4 | −37.2 (−40.5 to −33.3) |
| Evidential negation, including “denies” | 41.6 vs 49.0 | −9.3 (−13.6 to −5.2) | 69.4 vs 50.8 | 16.9 (13.5 to 20.3) |
| “Negative for” | 25.1 vs 31.7 | −2.1 (−4.8 to 0.6) | 1.0 vs 0.8 | 0.3 (0.0 to 0.5) |

Attending physicians with both note types. Mayo Clinic: 150 physicians at 20 EDs, December 2024 to March 2026; 50,213 HPIs with and 126,733 without ambient AI; exposure from a note-level consent sentence; mostly Abridge, with a small proportion of Ambience. Stanford: 105 physicians (Epic provider type Physician), September 2025 to September 2026; 8,794 HPIs with and 93,684 without AI contribution. Adjusted differences are within physician, from the same linear probability model and code (physician fixed effects; age band, calendar month, acuity and chief-complaint group), with 95% CIs from a 2,000-replicate physician-cluster bootstrap. Negation forms are regular expressions (Section 1); evidential negation includes “denies” forms and attributed negation excludes them. “Negative for” was added after the other measures were fixed. Per 100 words, evidential negation fell at both systems (Mayo Clinic, −0.19; 95% CI, −0.27 to −0.12; Stanford, −0.15; 95% CI, −0.20 to −0.10).

**Table S10.** Primary wording outcomes by population and specification, percentage points (95% CI)

| **Population (clinicians; HPIs with and without AI)** | **Expanded negative reporting** | **“Denies”** | **Experience wording** | **Attribution wording** |
|---|---|---|---|---|
| Mayo Clinic, attending physicians, primary (150; 50,213 and 126,733) | 6.0 (4.4 to 7.3) | −10.2 (−14.5 to −5.9) | 50.0 (44.6 to 55.1) | 7.7 (6.9 to 8.4) |
| Mayo Clinic, advanced practice providers (79; 24,135 and 71,498) | 6.5 (5.1 to 7.8) | −8.0 (−14.6 to −0.8) | 46.9 (38.2 to 55.1) | 7.1 (6.2 to 8.0) |
| Mayo Clinic, residents and fellows (54; 2,299 and 8,617) | 5.4 (2.5 to 7.8) | −4.0 (−14.8 to 5.6) | 38.9 (27.5 to 49.1) | 7.7 (5.5 to 10.5) |
| Mayo Clinic, all clinicians (282; 76,653 and 208,935) | 6.2 (5.1 to 7.1) | −9.2 (−13.0 to −5.5) | 48.8 (44.2 to 52.8) | 7.5 (6.9 to 8.1) |
| *Sensitivity analyses, Mayo Clinic attending physicians* |  |  |  |  |
| Longer window, January 2024 to March 2026 (150; 50,221 and 233,807) | 6.2 (4.5 to 7.5) | −11.1 (−15.8 to −6.7) | 50.8 (45.5 to 55.9) | 7.8 (7.1 to 8.5) |
| Adjusted for ED (150; 50,213 and 126,733) | 6.0 (4.4 to 7.4) | −10.2 (−14.4 to −5.9) | 50.2 (44.9 to 55.3) | 7.7 (6.9 to 8.4) |
| *Stanford reference* |  |  |  |  |
| Stanford, attending physicians (105; 8,794 and 93,684) | 62.2 (56.5 to 67.5) | −36.7 (−40.0 to −32.9) | 60.8 (57.3 to 63.9) | 12.8 (11.6 to 14.1) |
| Stanford, all clinicians, main analysis (122; 10,120 and 97,622) | 62.4 (57.3 to 67.5) | −36.7 (−40.1 to −33.1) | 59.5 (56.0 to 62.8) | 12.5 (11.3 to 13.8) |

Adjusted differences are within clinician, from the model in Table S9. Mayo Clinic populations are from December 2024 to March 2026 unless stated; ambient AI was not in routine use before December 2024, so the longer window adds almost only notes without AI (8 notes with AI). The sensitivity analyses are of Mayo Clinic attending physicians and changed no estimate by more than 1.2 points. Advanced practice providers were physician assistants and nurse practitioners. The wide trainee interval for “denies” reflects 54 trainees, 26 with at least 10 notes of each type. The Stanford main analysis included 105 physicians, 7 residents or fellows, 4 physician assistants and 6 clinicians of other or unknown type.

### Additional results

#### Note length and readability

Median HPI length was 183 words with AI contribution and 110 without (adjusted difference, 77 words; 95% CI, 72 to 83). Median whole-note length was 6,264 and 7,423 attributed characters (adjusted difference, −1,472; 95% CI, −1,759 to −1,141), and the HPI made up 19% and 9% of the note. Flesch-Kincaid grade did not differ (adjusted difference, −0.1; 95% CI, −0.5 to 0.4).

Negation. Evidential negation overall fell from 0.80 to 0.72 uses per 100 words (adjusted difference, −0.20; 95% CI, −0.27 to −0.14) and accounted for 37% of negations in notes with AI contribution and 46% in notes without.

#### Subgroups

The adjusted difference in expanded negative reporting ranged from 59 to 70 percentage points across patient race, Hispanic ethnicity, sex, interpreter need and language subgroups among adults, and was 42 points among patients younger than 18 years. Credibility-undermining keywords were too rare in notes with AI contribution for subgroup comparison; in notes without AI contribution, they ranged from 0.24% among Asian patients to 0.70% among Black patients.

#### Spillover

Among 95 adopters and 148 never-adopters, DAX-associated wording in adopters’ own notes without AI contribution was 0.8 to 2.1 percentage points lower than the pre-adoption level of 5.2% after adoption, and “denies” showed no clear change (Figure S1).

#### Experience and acceptance

For each draft-final pair, prior use was the number of the clinician’s notes with AI contribution before the pair’s month (median, 101). Drafts were left unchanged in 38% of pairs from clinicians in the lowest third of prior use (fewer than 65 notes), 55% in the middle third and 53% in the highest third (174 or more), a difference between highest and lowest of 14 percentage points (95% CI, −5 to 33; 1,033 pairs from 97 clinicians; clinician-cluster bootstrap). Within clinicians, across 11,572 notes with AI contribution from 127 clinicians from February 2025 through September 2026, the ambient share of note characters did not rise with cumulative use (change per doubling of prior notes, −0.6 percentage points; 95% CI, −1.4 to 0.3; clinician and calendar-month fixed effects). The comparison across clinicians may reflect editing style rather than experience.

#### Change in DAX output in 2026

Attribution wording in notes with AI contribution fell from about 17% to 8% beginning in the week of July 20, experience wording fell from about 65% to 24% by the week of August 31, and “reports” rose from 2.4 to 3.4 uses per note. Experience wording fell for 90% of the 50 clinicians with notes with AI contribution before and after the change. DAX exports contained no model or version identifier.

**Figure S1.**
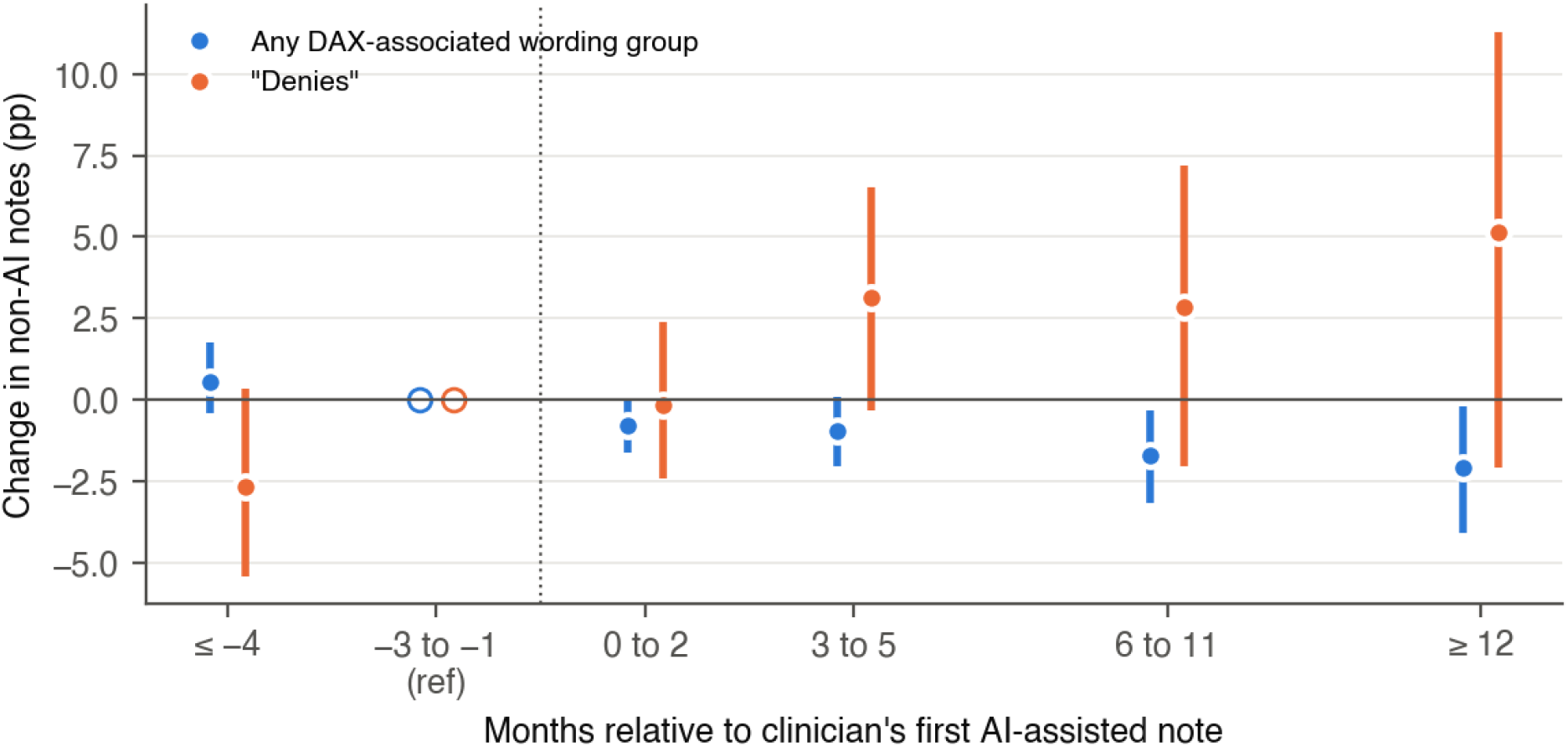
Change in DAX-associated wording and “denies” in adopters’ own notes without AI contribution, by month relative to first note with AI contribution. The reference period is months −3 to −1; never-adopters provide calendar trends.

**Figure S2.**
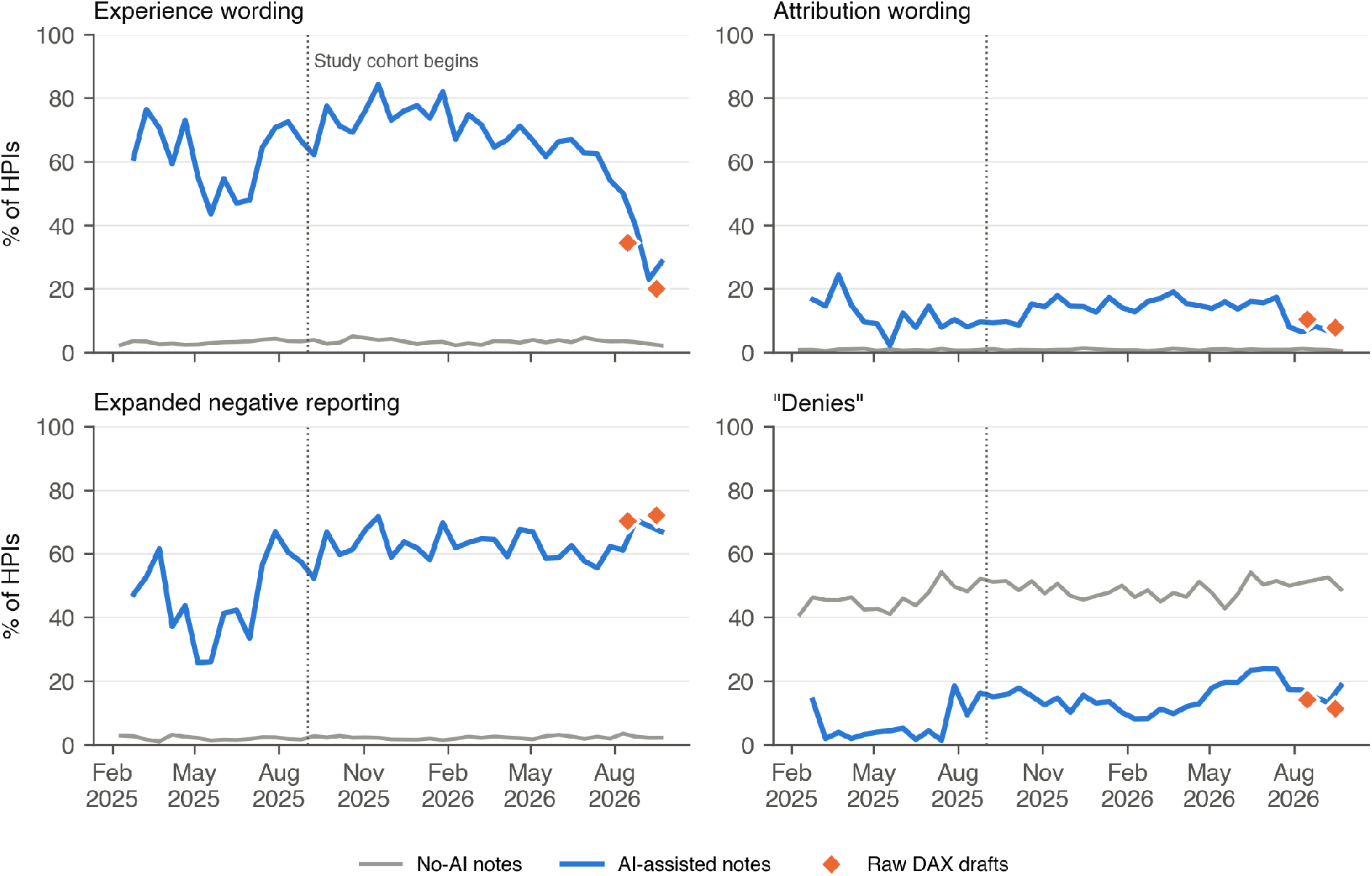
**Wording in histories of present illness (HPIs) with and without AI contribution by 2-week period, February 2025 to September 2026.** Lines show the percentage of HPIs containing expanded negative reporting, “denies,” experience wording and attribution wording (defined in Figure 1 of the main text), separately for notes with and without AI contribution. Periods with fewer than 30 notes with AI contribution are omitted. Diamonds show raw DAX drafts from the August and September 2026 draft-final pairs. The study cohort begins in September 2025; earlier notes are the development notes. No DAX model or version identifier was available.

## Notes

### Competing Interest Statement

The authors have declared no competing interest.

### Author Declarations

The Institutional Review Board of Stanford University gave ethical approval for this work (protocol 87435) and waived the requirement for informed consent. The Institutional Review Board of Mayo Clinic gave ethical approval for the replication analysis (protocol 26-006456); encounters of patients who declined Minnesota research authorization were excluded.

